# Trends and Variations in Prescribing FDA-approved Medications for Alzheimer’s Disease: A Multi-Source Cohort Study from 2015-2025

**DOI:** 10.64898/2026.12.01.26369402

**Authors:** Weimin Meng, Wenyu Song, Chengrong Wang, Pei Zhuang, Qian Li, Joel Page, Stephen D. Anton, Glenn E. Smith, Steven T. DeKosky, Kenneth J. Mukamal, David W. Bates, Rui Yin

## Abstract

**Background:** The therapeutic landscape for Alzheimer’s disease (AD) has evolved with the introduction of disease-modifying therapies (DMTs). However, longitudinal population-level evidence characterizing prescribing trends across both established symptomatic and emerging disease-modifying therapies remains limited.

**Methods:** This retrospective cohort study analyzed electronic health record data from OneFlorida+ clinical research network and Mass General Brigham (MGB) health care system between October 2015 and December 2025. Among nearly 35 million patients in these data sources, 191 579 adults aged 45 years or older had an AD diagnosis, including 118 650 with at least one recorded prescription for an FDA-approved AD medication. We used Joinpoint regression and interrupted time-series analysis to characterize temporal trends in monthly prescribing rates and assessed prescribing variation across demographic subgroups.

**Findings:** Prescribing rates increased after January 2022 in OneFlorida+ (monthly percentage change [MPC], 1.08%; 95% CI, 0.13%-2.04%) and September 2023 in MGB (MPC, 1.42%; 95% CI, 0.92%-1.92%). Men consistently had higher prescribing rates, whereas patients aged 85 years or older had the lowest rates. DMT prescribing increased following Medicare coverage of lecanemab, particularly in MGB (0.4% in 2023 to 20.7% in 2025), whereas prescribing of cholinesterase inhibitors and memantine increased in OneFlorida+ but declined or remained stable in MGB. Age-related variations were the largest across medication classes, while race-related variations were more pronounced in OneFlorida+ than in MGB.

**Interpretation:** Prescribing patterns of FDA-approved AD medications evolved substantially over approximately a decade, with distinct trajectories across medication classes, demographic groups, and clinical data sources. These findings highlight the value of longitudinal population-level surveillance for monitoring treatment adoption, identifying prescribing variations, and informing equitable implementation of emerging AD therapies.

**Funding:** University of Florida Clinical and Translational Science Institute, NIH/NCATS, and Florida Department of Health.

**Research in context:** *Evidence before this study:* We searched PubMed using search terms related to Alzheimer’s disease (AD), antidementia medications, prescribing, and temporal trends. We searched for articles published between Jan 1, 2015, and Nov 1, 2026, with no language restrictions, and identified 39 publications. Previous studies in Europe reported heterogeneous prescribing trends of symptomatic therapies across countries, with higher treatment initiation rates among younger patients and among men. A study of 350 197 US nursing home residents with dementia found declining use of symptomatic therapies between 2011 and 2018. More recently, a US Medicare study identified lower lecanemab uptake among Black, Hispanic, and socioeconomically disadvantaged patients. However, longitudinal evidence examining prescribing trends and demographic variations across both symptomatic therapies and disease-modifying therapies (DMTs) in the US remains limited.

*Added value of this study:* To our knowledge, this is one of the first large-scale longitudinal studies to characterize population-level prescribing trends across both established symptomatic therapies and DMTs for AD in the United States. Using longitudinal electronic health record data from two independent US clinical data sources covering nearly 35 million individuals, we examined prescribing patterns among 191 579 adults with AD over approximately a decade. By evaluating distinct medication classes within a common longitudinal framework, this study provides a population-level perspective on how prescribing patterns have evolved alongside changes in the AD therapeutic landscape. We found that overall prescribing rates of FDA-approved AD medications increased over approximately a decade, with distinct trajectories across medication classes and clinical data sources. Symptomatic medication prescribing increased in OneFlorida+ but declined or remained stable in Mass General Brigham (MGB), whereas DMT prescribing increased in both cohorts, particularly in MGB. Prescribing patterns also varied across demographic groups, with the largest differences observed by age. These findings provide contemporary real-world evidence of heterogeneous treatment adoption across patient populations and clinical settings.

*Implications of all the available evidence:* As the therapeutic landscape for AD continues to evolve, longitudinal population-level monitoring of medication prescribing is increasingly important for understanding how established and emerging therapies are adopted in routine clinical practice. Our findings demonstrate that changes in AD medication prescribing have not been uniform across medication classes, demographic groups, or clinical data sources. These variations highlight the importance of evaluating treatment adoption beyond overall prescribing trends, particularly as DMTs become more widely available. Continued real-world surveillance, complemented by studies incorporating clinical eligibility, health care access, and treatment outcomes, may help distinguish differences in clinical treatment needs from potential barriers to care and inform public health strategies to support equitable implementation of emerging AD therapies.

## Introduction

Alzheimer’s disease (AD), the most common cause of dementia, affects an estimated 7.2 million US adults aged 65 years or older and imposes substantial clinical, societal, and economic burdens.^1^ By 2060, this number is projected to reach 13.8 million in the US,^2^ but there is still no cure for AD. The annual cost of caring for individuals with AD and related dementias exceeds $380 billion in the United States (US) and is projected to rise substantially as the population ages.^1^ Despite recent therapeutic advances, medications currently approved by the US Food and Drug Administration (FDA) provide symptomatic benefit or modest slowing of disease progression. For more than two decades, FDA-approved medications primarily consisted of symptomatic therapies, including cholinesterase inhibitors (donepezil, rivastigmine, and galantamine) and memantine, which may provide modest symptomatic benefit but do not modify the underlying disease process.^3^ More recently, the approval of amyloid-targeting monoclonal antibodies (i.e., lecanemab and donanemab) has expanded the therapeutic landscape to involve disease-modifying therapies (DMTs).^4,5^ Given the availability of multiple FDA-approved therapies for AD, characterizing population-level long-term prescribing patterns is essential for understanding the evolution of prescribing practices, informing health care delivery, and promoting equitable access in AD care.

Nevertheless, evidence characterizing long-term changes in prescribing patterns across the full range of FDA-approved AD medications remains limited.^6–8^ Prior studies have reported that fewer than half of eligible patients receive symptomatic therapies within the first year of diagnosis^9^ and that a substantial proportion of patients with AD receive no FDA-approved medication during the study period.^10^ Prescribing variations have also been documented across demographic groups, including sex, race, and ethnicity.^6,9^ However, much of the existing evidence has focused on individual medication classes, selected patient populations, or relatively short observation periods, leaving limited understanding of how prescribing patterns have evolved across different therapeutic classes over time.^6,9^ Importantly, although symptomatic therapies and DMTs differ substantially in their clinical indications, eligibility requirements, and administration,^11,12^ examining their distinct prescribing trajectories within a common longitudinal framework may provide valuable insights into how established treatments and emerging therapies are being utilized during the evolving AD treatment landscape. Furthermore, evaluating these prescribing trajectories across independent clinical data sources may help identify differences in treatment adoption across patient populations and real-world care settings.

In this study, we conducted a longitudinal, population-level cohort study using electronic health record (EHR) data from OneFlorida+ (∼26 million participants) and Mass General Brigham (MGB, ∼9 million participants), two large and independent US clinical data sources, to characterize long-term trends and demographic variations in the prescribing of FDA-approved AD medications. We evaluated temporal changes in prescribing rates across medication classes, assessed changes coinciding with key clinical or policy events, and quantified prescribing variations across demographic subgroups. Rather than evaluating individual treatment decisions or clinical effectiveness, this study aimed to provide a comprehensive population-level assessment of how AD medication prescribing patterns have evolved over time. These findings may inform ongoing surveillance of treatment adoption and support efforts to identify potential gaps in the implementation of emerging AD therapies.

## Methods

### Study design and cohort

This retrospective cohort study used de-identified EHR data from OneFlorida+ clinical research network and MGB health care system, two large US clinical data sources (Figure 1A). OneFlorida+ is a multicenter clinical research network comprising health care systems across seven US states, whereas MGB is an integrated health care system based in Greater Boston, Massachusetts. Analyses were conducted separately within each data source using structured demographic, diagnosis, and medication data. This study was reviewed and approved by the institutional review boards of the University of Florida and Mass General Brigham, with a waiver of informed consent. This study is reported in accordance with the Strengthening the Reporting of Observational Studies in Epidemiology (STROBE) reporting guideline.

**Figure 1.**
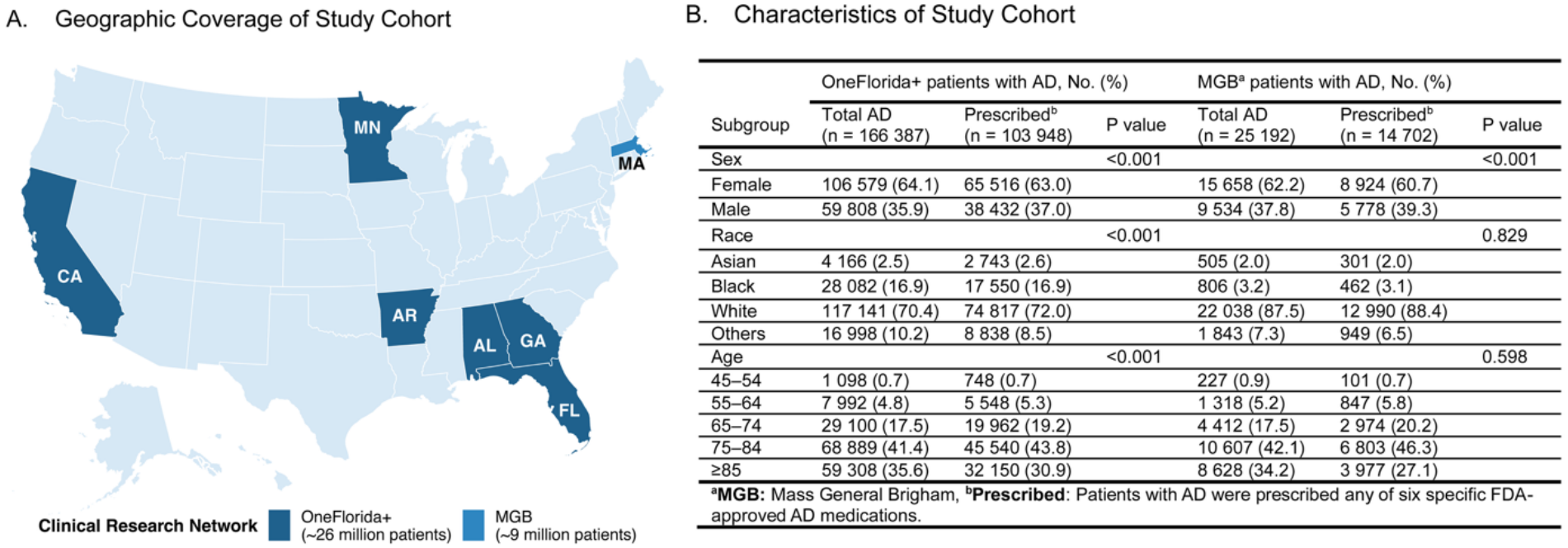
Study population and cohort characteristics. (A) Geographic distribution of the OneFlorida+ and MGB cohorts. (B) Demographic characteristics of the overall AD cohort and the study group with at least one prescribed FDA-approved AD medication in each data source.

Among approximately 35 million patients represented in the OneFlorida+ and MGB, eligible patients were adults aged 45 years or older with at least one recorded International Classification of Diseases, Tenth Revision (ICD-10) diagnosis code for AD (F00.* or G30.*) during the study period (OneFlorida+, October 2015 to June 2024; MGB, January 2017 to December 2025). The use of ICD codes to identify patients with AD is consistent with common practice in previous large-scale EHR-based studies.^13^ Details of cohort selection are provided in Supplementary Figure 1.

### Procedures

We evaluated six FDA-approved AD medications categorized into three therapeutic classes: cholinesterase inhibitors (ChEIs, including donepezil, rivastigmine, and galantamine), memantine, and DMTs (lecanemab and donanemab). Aducanumab was excluded because it was discontinued in 2024.^14^ Medication exposure was identified using RxNorm Concept Unique Identifiers (RXCUIs) shown in Supplementary Table 1. Demographic subgroups were defined using structured EHR demographic fields for sex, race, and age. Sex was categorized as female or male. Race was categorized as White, Black, Asian, or Other. Age was categorized into five groups: 45 to 54, 55 to 64, 65 to 74, 75 to 84, and 85 years or older. For trend and variation analyses, race was further categorized as White and Non-White (Black, Asian, or Other) because some monthly counts for individual racial minority groups were small or absent, which could lead to unstable estimates.

### Outcomes

Monthly prescribing rates were defined as the proportion of patients with AD who had at least one recorded prescription for an FDA-approved AD medication within a predefined observation window with each calendar month. For each month, the denominator included all patients whose first recorded AD diagnosis occurred on or before that month, whereas the numerator included those denominator-eligible patients with at least one recorded prescription during a window spanning from 1 month before through 3 months after the corresponding month. This observation window was intended to account for variability in prescription timing and refill patterns in routine clinical practice. Specifically, the 1-month look-back period was used to capture recent prescriptions potentially reflecting ongoing treatment, whereas the 3-month look-forward period was intended to accommodate subsequent prescriptions and treatment adjustments, including follow-up intervals described in AD clinical studies.^4,15^ Accordingly, monthly prescribing rates represented the proportion of patients with a recorded prescription within the specified observation window rather than the proportion receiving a new prescription during that calendar month. Prescription records extending beyond the study periods were extracted to ensure complete observation windows for months included in the analyses (Supplementary Figure 1). Each eligible patient contributed at most once to the numerator and denominator for a given calendar month but could contribute to multiple months during the study period. Annual prescribing rates were calculated by summing monthly numerator and denominator counts within each calendar year, representing pooled patient-month proportions instead of proportions of unique patients prescribed AD medications. Because fewer than 6 months of data were available for OneFlorida+ in 2015, annual prescribing rates were calculated beginning in 2016.

### Statistical analysis

#### Prescribing trend analysis

Temporal trends in monthly prescribing rates of FDA-approved AD medications were evaluated using Joinpoint regression.^16^ For each trend segment identified by the model, monthly percentage changes (MPCs) and corresponding 95% confidence intervals (CIs) were estimated. As a complementary analysis, interrupted time-series (ITS) models^17^ were used to characterize changes in prescribing trends associated with key clinical or policy events.^18,19^ ITS models estimated changes in prescribing trajectories before and after each event, expressed as percentage-point changes per month. Additional model specifications are provided in the Supplementary Methods.

#### Demographic differences

Demographic characteristics were compared between patients with and without any recorded prescriptions for FDA-approved AD medications during the study period using χ^2^ tests. Odds ratios (ORs) and 95% CIs were estimated to assess differences in prescribing rates across demographic subgroups, using the largest subgroup within each demographic category as the reference group. P values were adjusted for multiple comparisons, and two-sided *P* <.05 were considered statistically significant.

#### Prescribing variation analysis

Variations in AD medication prescribing were quantified using Gini coefficients^20^ and prescribing rate ratios (RRs).^21^ Gini coefficients were calculated annually for each demographic category to summarize differences in subgroup-specific prescribing rates weighted by subgroup size, with values ranging from 0 to 1, where higher values indicate greater variation. Poisson regression models^21^ were used to estimate prescribing rate ratios and corresponding 95% CIs.

All analyses were performed using Joinpoint Regression Program (version 5.0.2; National Cancer Institute) and R version 4.3.3 (R Foundation for Statistical Computing).

### Role of the funding source

The funders had no role in the design and conduct of the study; collection, management, analysis, and interpretation of the data; preparation, review, or approval of the manuscript; and decision to submit the manuscript for publication.

## Results

### Study population

A total of 191 579 patients with AD met the eligibility criteria, including 166 387 from OneFlorida+ and 25 192 from MGB (Figure 1B). In both cohorts, most patients were female (OneFlorida+, 64.1%; MGB, 62.2%) and aged 75 years or older (OneFlorida+, 77.0%; MGB, 76.4%). The racial composition differed between two study cohorts, with a higher proportion of White patients in MGB than in OneFlorida+ (87.5% vs 70.4%). Overall, 103 948 patients (62.5%) in OneFlorida+ and 14 702 patients (58.4%) in MGB received at least one FDA-approved AD medication during the study period. Compared with the total AD cohorts, patients prescribed FDA-approved AD medications were more likely to be aged 75 to 84 (OneFlorida+, 43.8%; MGB, 46.3%) and less likely to be aged 85 years or older in both cohorts. Demographic characteristics of the overall and prescribing cohorts are summarized in **Figure 1B**.

### Subgroup differences in AD medication prescribing

Demographic characteristics differed between patients with and without recorded prescriptions for FDA-approved AD medications in OneFlorida+ by sex, age, and race (all *P* <.001; Figure 1B, Supplementary Tables 2 and 3). In MGB, differences were observed by sex (*P* <.001), but not by race (*P* =.829) or age (*P* =.598). In subgroup analyses, male patients were more likely than female patients to be prescribed FDA-approved AD medication (OneFlorida+: OR, 1.12; 95% CI, 1.10-1.15; MGB: OR, 1.27; 95% CI, 1.24-1.30). Compared with patients aged 75 to 84 years, those aged 85 years or older were less likely to be prescribed AD medications (OneFlorida+: OR, 0.60; 95% CI, 0.59-0.62; MGB: OR, 0.52; 95% CI, 0.51-0.53). In OneFlorida+, Black patients (OR, 0.94; 95% CI, 0.92-0.97) and patients of other races (OR, 0.61; 95% CI, 0.59-0.63) were less likely to be prescribed AD medications compared with White patients. In MGB, lower prescribing was observed only among patients of other races compared with White patients (OR, 0.74; 95% CI, 0.67-0.81).

### Temporal trends in FDA-approved AD medication prescribing

Joinpoint regression identified distinct temporal changes in monthly prescribing rates of FDA-approved AD medications in both cohorts (Figure 2). In OneFlorida+, prescribing rates increased from October 2015 to July 2018 (MPC, 0.44%; 95% CI, 0.33%-0.54%; *P* <.001), remained relatively stable through January 2022 (MPC, -0.08%; 95% CI, -0.15% to -0.01%; *P* =.02), and subsequently increased during January to September 2022 (MPC, 1.08%; 95% CI, 0.13%-2.04%; *P* =.03) before continuing to increase at a slower rate through June 2024 (MPC, 0.26%; 95% CI, 0.13%-0.40%; *P* <.001). In MGB, prescribing rates increased initially from January to December 2017 (MPC, 1.32%; 95% CI, 0.06%-2.60%; *P* =.04), remained stable through September 2023 (MPC, -0.02%; 95% CI, -0.09% to 0.05%; *P* =.59), and then increased following Medicare coverage for lecanemab (September 2023 to January 2025; MPC, 1.42%; 95% CI, 0.92%-1.92%; *P* <.001), with a continued but slower increase thereafter (January to December 2025; MPC, 0.62%; 95% CI, 0.04%-1.19%; *P* =.04). Interrupted time-series (ITS) analyses further showed significant increases in prescribing rates after the onset of the COVID-19 pandemic in OneFlorida+ (0.20 percentage points per month; *P* <.001) and Medicare coverage for lecanemab in MGB (0.53 percentage points per month; *P* <.001) (Supplementary Table 4 and Supplementary Figure 2).

**Figure 2.**
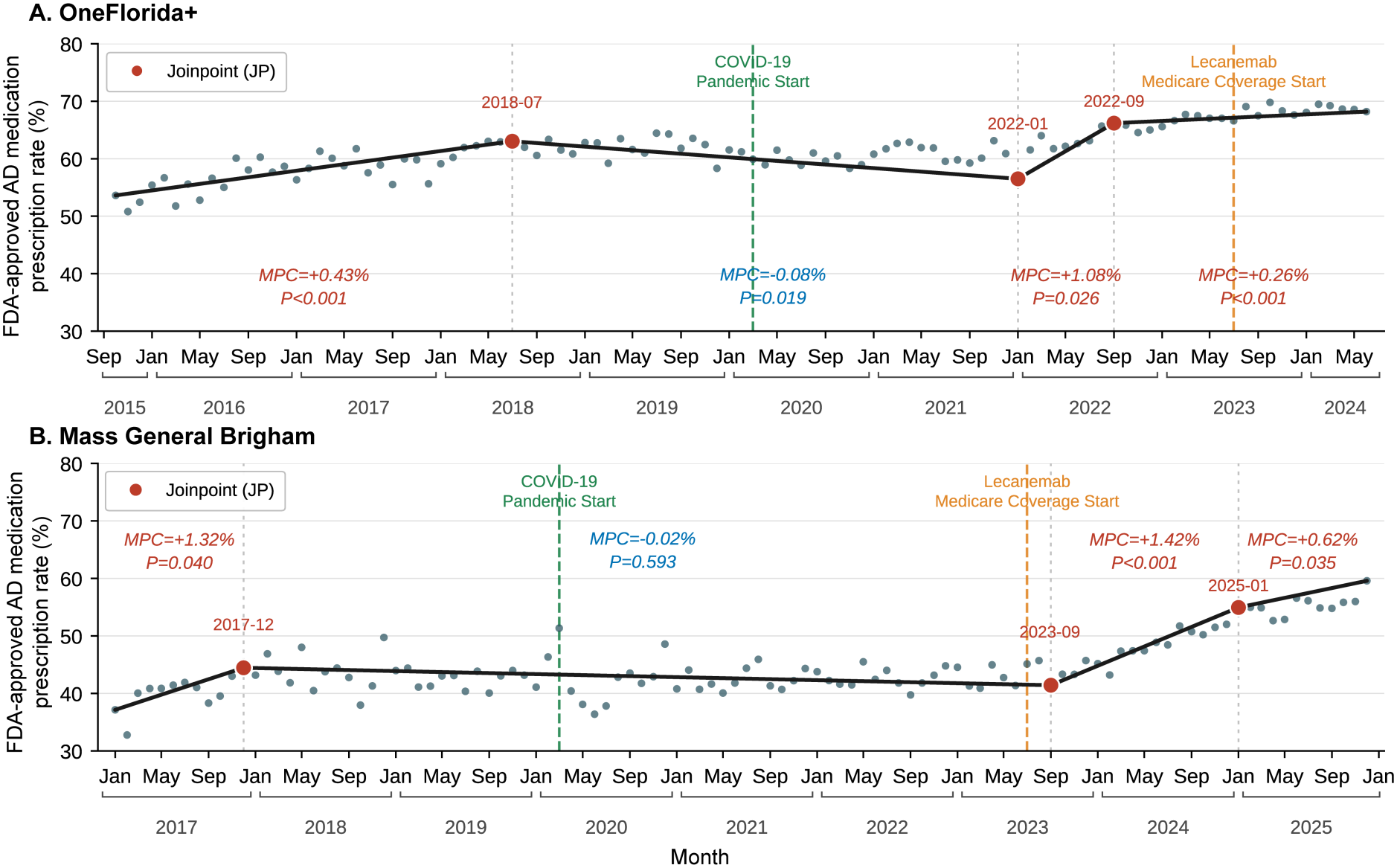
Temporal trends in monthly FDA-approved AD medication prescribing rates. (A) OneFlorida+. (B) MGB. Red circles indicate Joinpoints identified by Joinpoint regression. Dashed vertical lines indicate the onset of COVID-19 pandemic and the initiation of Medicare coverage for lecanemab.

### Prescribing trends by demographic subgroup

Annual prescribing rates differed across demographic subgroups in both cohorts (Figure 3 and Supplementary Data). Male patients consistently had higher prescribing rates than female patients throughout the study period in both OneFlorida+ and MGB. Racial differences were more pronounced in OneFlorida+, where prescribing rates increased more among White than Non-White patients over the study period (+13.2% vs +4.5%). Similar but less pronounced patterns were observed in MGB. Across both cohorts, patients aged 85 years or older had the lowest prescribing rates. Subgroup-specific Joinpoint analyses further supported these findings (Supplementary Tables 5 and 6). In OneFlorida+, prescribing rates increased more rapidly among White than Non-White patients following the COVID-19 pandemic (MPC, 0.76% vs 0.23%). In MGB, a significant increase in prescribing rates after Medicare coverage for lecanemab was observed among White patients (MPC, 1.57%; *P* <.001), whereas no significant increase was observed in Non-White patients.

**Figure 3.**
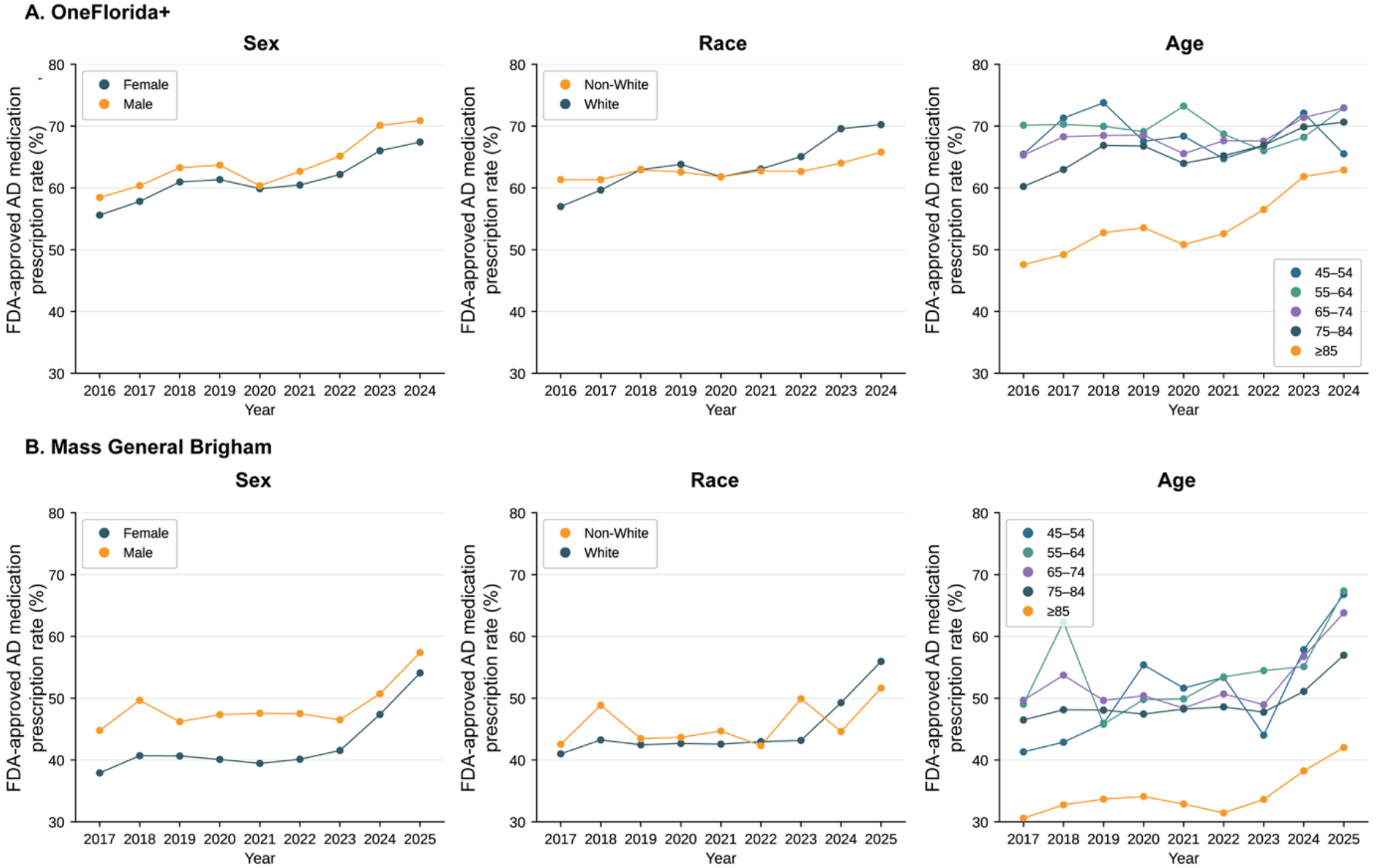
Annual prescribing rates of FDA-approved AD medications by demographic subgroup. (A) OneFlorida+. (B) MGB. Within each panel, columns represent sex, race, and age subgroups. Annual prescribing rates were calculated aggregating monthly prescribing counts within each calendar year.

### Prescribing trends by medication class

Distinct prescribing patterns were observed across medication class (Figure 4). In OneFlorida+, prescribing rates increased for both ChEIs and memantine, with a greater increase in memantine (+10.1% vs +6.8%). In contrast, ChEI prescribing rates declined slightly in MGB (-3.2%), whereas the prescribing rates of memantine remained relatively stable (+0.5%). Prescribing rates of DMT increased rapidly in both cohorts. In OneFlorida+, DMT prescribing rates increased from 0.2% in 2023 to 0.9% in 2024 (+0.7%), whereas in MGB, it increased from 0.4% in 2023 to 20.7% in 2025. This increase occurred against a very low baseline in 2023, particularly in MGB, coinciding with the early introduction of DMTs into routine clinical practice, and may reflect increasing treatment adoption following expanded Medicare coverage. Joinpoint analyses supported these findings, demonstrating rapid increases in DMT prescribing rates following Medicare coverage of lecanemab in both cohorts, with continued growth in MGB despite concurrent declines in ChEI and memantine prescribing rates (Supplementary Tables 7 and 8).

**Figure 4.**
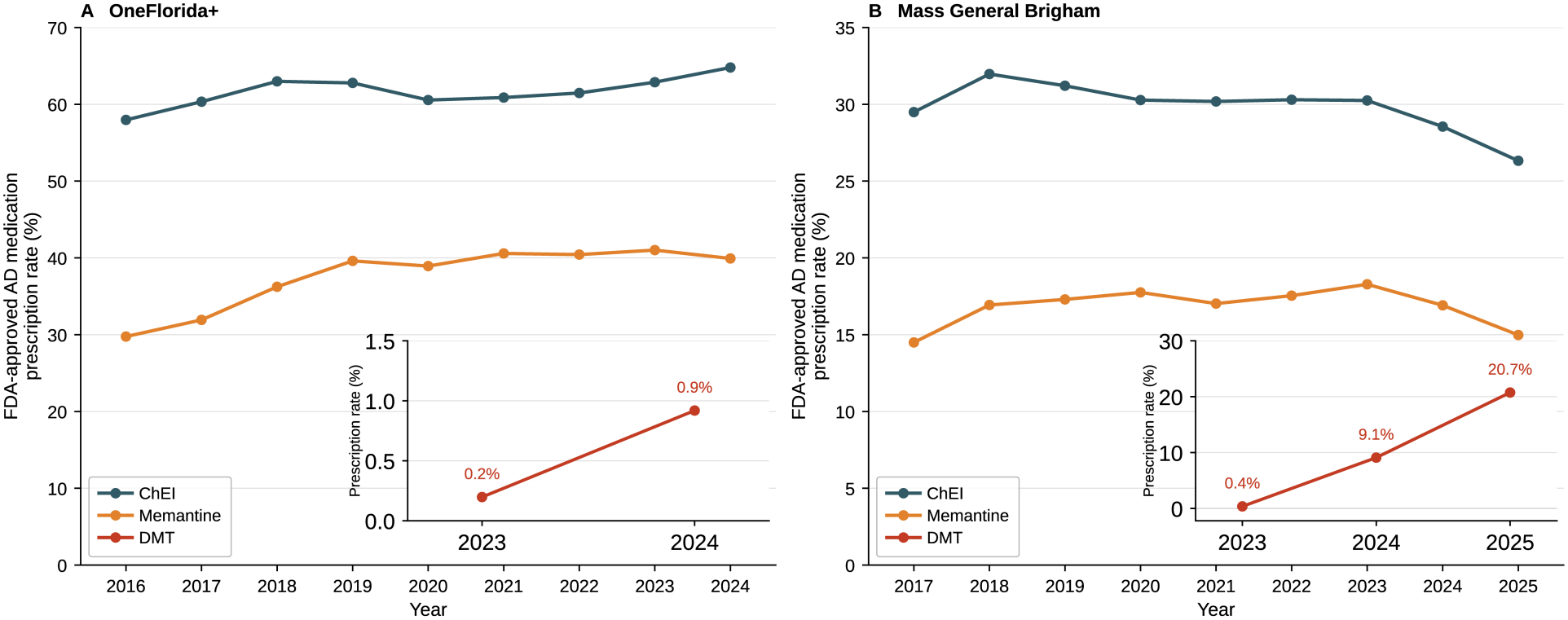
Annual prescribing rates of FDA-approved AD medication by medication class. (A) OneFlorida+. (B) MGB. Lines represent ChEIs and memantine, and DMTs. Insets show DMT prescribing rates on an expanded y-axis scale. Annual prescribing rates were calculated by aggregating monthly numerator and denominator counts within each calendar year.

### Variations in AD medication prescribing

Age-related variations were the greatest across medication classes in both cohorts according to Gini coefficients and prescribing rate ratio (RR) analyses (Figure 5 and Supplementary Data). In OneFlorida+, age-related variations declined over time for both ChEIs and memantine. Similar trends were observed in MGB, although age-related variations remained substantial for DMTs (Supplementary Figure 3). RR analyses yielded these findings. Compared with patients aged 75 to 84 years, those aged 85 years or older consistently had lower prescribing rates across medication classes, with the largest variation observed for DMT in OneFlorida+ (RR, 0.01; 95% CI, 0.01-0.01) and MGB (RR, 0.23; 95% CI, 0.07-0.75). Race-related variations in symptomatic medication prescribing rates were more pronounced in OneFlorida+, where Non-White patients had lower prescribing rates than White patients, particularly for memantine (RR, 0.83; 95% CI, 0.73-0.95). In contrast, sex-related variations were relatively small and showed an overall decline in both cohorts (Supplementary Tables 9 and 10).

**Figure 5.**
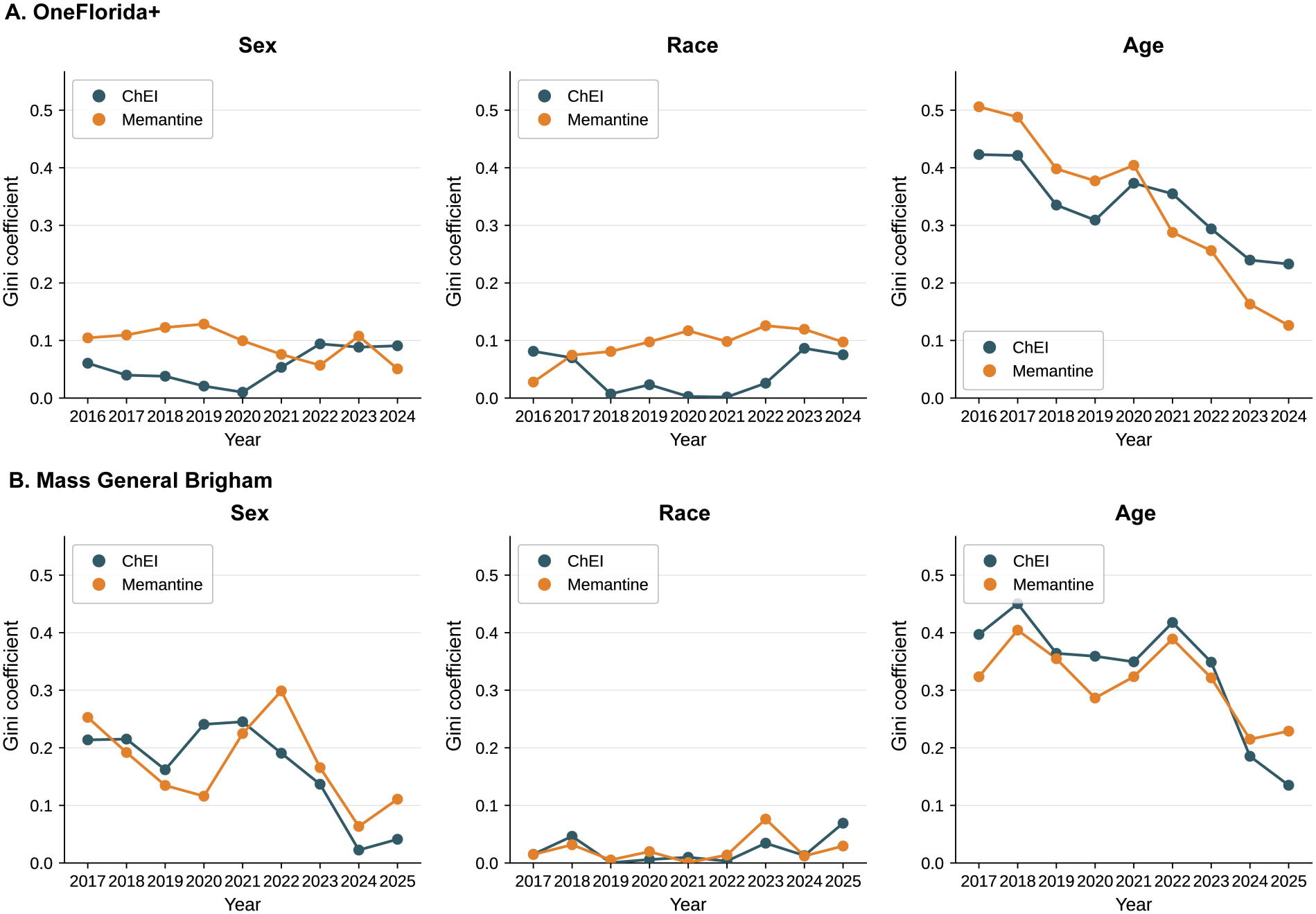
Annual variations in prescribing FDA-approved AD medication by demographic subgroup and medication class. (A) OneFlorida+. (B) MGB. Columns represent ChEIs and memantine, respectively. Rows represent sex-, race-, and age-related variations. Annual variations were quantified using Gini coefficients calculated from subgroup-specific prescribing rates weighted by subgroup size. Gini coefficients range from 0 to 1, with higher values indicating greater variations in prescribing rates across demographic subgroups.

## Discussion

The treatment landscape for AD has evolved substantially over the past decade, particularly with the introduction of DMTs. In this longitudinal, population-level study of 191 579 patients with AD from two large US clinical data sources, we characterized prescribing patterns of FDA-approved AD medications over approximately a decade. Overall prescribing rates increased over time, with distinct trajectories across medication classes and demographic groups. Changes in prescribing rates also coincided with major clinical and policy milestones, including the COVID-19 pandemic and Medicare coverage of lecanemab. Despite overall increases, age- and race-related variations persisted throughout the study period. Our findings provide contemporary real-world evidence of how AD medication prescribing patterns have evolved across patient populations and clinical settings, highlighting the importance of continued population-level monitoring as emerging therapies become more widely adopted.

Prior US studies, largely based on pre-2020 data, reported stable or modest declines in prescribing rates, suggesting that use of symptomatic therapies had reached a plateau.^9,10,22,23^ Our findings extend these observations by demonstrating renewed increases in prescribing rates during the more recent decade. Early increases in both cohorts may reflect improvements in cognitive impairment detection and follow-up care, potentially supported by initiatives such as the Medicare Annual Wellness Visit.^24^ The subsequent period of relatively stable prescribing rate was followed by renewed increases that coincided with recovery after the COVID-19 pandemic in OneFlorida+ and with Medicare coverage of lecanemab in MGB. In OneFlorida+, the increase could reflect rebound after disruptions to in-person care during the pandemic.^25^ Delayed diagnosis and treatment^26^, together with social isolation and psychological distress^27^, may have increased subsequent demand for clinical evaluation and treatment. In MGB, Medicare coverage of lecanemab, along with access to specialty memory clinics^28^ and amyloid PET imaging, may have contributed to more rapid uptake of DMTs. These findings suggest that real-world prescribing patterns have evolved alongside changes in health care delivery and the therapeutic landscape for AD.

AD medication prescribing rates differed consistently across demographic groups. Male patients had higher prescribing rates than female patients in both cohorts, consistent with some previous studies,^7,29^ although the opposite pattern has also been reported.^30^ The mechanisms underlying these sex differences remain uncertain and may involve differences in medication tolerability, prescribing practices, or other clinical factors.^31^ Racial variations were also evident, with prescribing rates increasing more rapidly among White than Non-White patients. These differences became more pronounced following the COVID-19 pandemic in OneFlorida+ and after Medicare coverage of lecanemab in MGB, suggesting that recent changes in the therapeutic landscape may not have been adopted equally across patient populations. Previous studies have similarly reported racial variations in both symptomatic medication use and early uptake of lecanemab.^9,10,23,29^ Additionally, patients aged 85 years or older had the lowest prescribing rates, consistent with prior Medicare analysis showing lower medication use among older patients with greater comorbidity burden.^23^

Prescribing trajectories also differed by medication class. In OneFlorida+, the prescribing rates of both ChEIs and memantine increased over time, with larger increases observed for memantine, consistent with continued reliance on symptomatic therapies. Because memantine is primarily indicated for moderate-to-severe AD,^3^ this pattern may reflect continued treatment needs later in the disease course. In contrast, MGB demonstrated increasing prescribing rates of DMTs accompanied by declining ChEI prescribing rates, consistent with changing prescribing patterns following the introduction of antiamyloid therapies. Nevertheless, real-world implementation of DMTs remains challenging because of eligibility assessment, biomarker requirements, safety monitoring for amyloid-related imaging abnormalities, and uncertainty regarding long-term effectiveness.^4,28^

Using both Gini coefficients and prescribing rate ratios, we found that prescribing variations generally decreased over time but persisted throughout the study period. Age-related variations were consistently the largest across medication classes and both cohorts. These findings are consistent with factors identified in previous studies, including differences in expected treatment benefit, treatment-related risk, access to specialty care, and eligibility for newer therapies.^4,5,22,23^ Although sex- and race-related variations declined over time, age-related variations remained substantial for DMTs, likely reflecting current indications that limit their use to patients with early-stage disease.^4,28^ Continued monitoring of prescribing patterns may help health care systems identify implementation gaps, evaluate the equitable adoption of emerging therapies, and distinguish clinically appropriate treatment selection from barriers to treatment access.^32^

To the best of our knowledge, this is the first large-scale longitudinal study to characterize prescribing trends and demographic variations across both symptomatic and disease-modifying AD therapies using multiple US clinical data sources over approximately a decade. The use of granular longitudinal EHR data enabled a comprehensive assessment of prescribing patterns during a period of major changes in the AD therapeutic landscape. The consistency of findings across two independent large data sources enhances the generalizability of the observed prescribing patterns despite differences in patient populations and regional practice settings. These findings provide a benchmark for monitoring the implementation of emerging therapies and identifying patient populations with persistently lower treatment utilization as the AD medication prescribing landscape continues to evolve.

This study has several limitations. First, although the study included two large clinical data sources representing diverse geographic regions and patient populations, the findings may not be generalizable to all US clinical settings. Differences in patient characteristics, data capture, observation periods, and follow-up patterns between the 2 cohorts may also have contributed to variations in prescribing rates. Second, AD was identified using a single recorded ICD-10 diagnosis code rather than biomarker-confirmed diagnoses, potentially leading to misclassification. Additionally, the denominator included patients with a previously recorded AD diagnosis without explicitly accounting for mortality, loss to follow-up, or continued clinical observation, which may have affected the estimated prescribing rate. Third, this population-level study relied on EHR prescription records, which may not consistently distinguish prescriptions from medication orders or administrations and do not establish medication adherence. Furthermore, prescribing differences across demographic groups were not fully adjusted for clinical characteristics, disease severity, treatment eligibility, or health care utilization and should therefore be interpreted descriptively rather than as evidence of inequitable treatment access. Fourth, the overlapping observation windows may have smoothed short-term fluctuations, and the study also did not evaluate treatment persistence, discontinuation, medication effectiveness, or subsequent clinical outcomes. Future studies incorporating validated AD phenotypes, refined denominator definitions, alternative prescription observation windows, and more comprehensive adjustment for clinical and health care-related factors are warranted to strengthen the robustness and interpretation of prescribing trends and demographic differences. Further investigations distinguishing symptomatic and disease-modifying therapies, accounting for differences in treatment eligibility and medication administration, and evaluating longitudinal treatment patterns and clinical outcomes may provide a more comprehensive understanding of real-world AD medication utilization and inform strategies to improve equitable access to care.

Overall, in this large-scale longitudinal cohort study, the prescribing rates of FDA-approved AD medication increased during a period of major changes in the AD therapeutic landscape. These findings highlight an evolving AD therapeutic landscape in which the increasing adoption of DMTs is accompanied by distinct prescribing trajectories for established symptomatic therapies across healthcare settings and patient populations. Continued surveillance of prescribing trends and variations will be essential to ensure equitable implementation of emerging therapies as the AD treatment landscape evolves.

## Data Availability

The de-identified participant data underlying this study are not publicly available because of institutional review board restrictions and patient privacy protections. Requests for data may be considered by the corresponding author and the participating institutions in accordance with applicable institutional policies and data use agreements.

## Contributors

W.M., W.S., R.Y., and P.Z. conceived and designed the study. W.M., W.S., Q. L., C.W., and R.Y. contributed to data acquisition, analysis, and interpretation. W.M. and C.W. performed the statistical analyses. W.M., W.S., and R.Y. drafted the manuscript. W.S. and R.Y. provided supervision and administrative, technical, or material support. R.Y. obtained funding. All authors critically reviewed the manuscript for important intellectual content. W.S. and R.Y. directly accessed and verified the underlying data. All authors had full access to the study data and approved the final manuscript.

## Declaration of interests

Dr Bates reported receiving equity from ValeraHealth, equity from Clew, equity from MDClone, personal fees and equity from AESOP, personal fees and equity from FeelBetter, and equity from Guided Clinical Solutions, and consulting with Releyens, outside the submitted work. Dr Bates has a patent issued on interoperative clinical decision support. No other disclosures were reported.

## Acknowledgements

This study was supported by the University of Florida Clinical and Translational Science Institute, which is supported in part by the NIH National Center for Advancing Translational Sciences under award number UL1 TR000064 and UL1 TR001427, and the Florida Department of Health Ed and Ethel Moore Alzheimer’s Disease Research Program (26A11). The content is solely the responsibility of the authors and does not necessarily represent the official views of the National Institutes of Health. We thank Jeffrey L. Schnipper, MD, MPH, Department of Medicine, Brigham and Women’s Hospital and Harvard Medical School, Boston, Massachusetts, for his thoughtful review of the manuscript. He received no financial compensation for this contribution.

## Notes

### Author Declarations

This study was reviewed and approved by the institutional review boards of the University of Florida and Mass General Brigham, with a waiver of informed consent.

