## Supplementary Materials for "Trends and Variations in Prescribing FDA-approved Medications for Alzheimer’s Disease: A Multi-Source Cohort Study from 2015-2025"

### Supplementary Material

#### Supplementary Methods

##### Joinpoint regression analysis

Joinpoint regression analysis (version 5.0.2; National Cancer Institute) was used to identify changes in monthly FDA-approved AD medication prescribing rates. Models allowing 0 to 4 joinpoints were evaluated over the study period to identify time points at which prescribing trends changed. The optimal number of joinpoints was determined using the weighted Bayesian information criterion (WBIC). For each identified segment, monthly percentage change (MPC), 95% CIs, and P values were estimated. Significant increases or decreases were defined as MPCs significantly different from zero, with 2-sided $P < 0.05$ considered statistically significant. The empirical quantile method was used to estimate 95% CIs.

##### Interrupted time-series analysis

Interrupted time-series analysis was performed using R version 4.3.3 (R Foundation). A segmented linear regression model was fitted with ordinary least-squares estimation. Monthly time was coded sequentially from 1 to N. The model included time, intervention period, and time after intervention for each of the three interruption points (the first joinpoint, the onset of the COVID-19 pandemic, and Medicare coverage of lecanemab) to estimate the baseline trend, immediate level changes, and post-intervention trend changes. The intervention indicator was coded as 0 before the intervention and 1 beginning in the intervention month. Time after intervention was coded as 0 before the intervention and sequentially from 1 after the intervention. Segment-specific slopes were reported as percentage-point changes per month. Residual autocorrelation was assessed up to 12 monthly lags. When autocorrelation was detected, Newey–West standard errors were applied with lag = 12. Hypothesis testing was based on 2-sided $P < 0.05$, and 95% confidence intervals were reported.

### Supplementary Tables

**Supplementary Table 1.** FDA-approved Alzheimer disease medications and corresponding RxNorm Concept Unique Identifier (RXCUI) codes.

| Drug Name | Num | RxCUI Codes |
| --- | --- | --- |
| **Lecanemab / Leqembi** | 16 | 2626143, 2626142, 2626149, 2626144, 2723403, 2626150, 2723408, 2723406, 2626147, 2626155, 2626153, 2626156, 2723411, 2626145, 2659968, 2626151 |
| **Donanemab / Kisunla** | 10 | 2687966, 2687965, 2687974, 2687967, 2687975, 2687972, 2687979, 2687968, 2687970, 2687976 |
| **Donepezil / Aricept** | 25 | 135447, 236559, 483068, 997220, 997226, 483073, 371957, 997223, 310009, 1100184, 997229, 310010, 1599802, 1599805, 1805420, 1599803, 1805425, 1858971, 997222, 997228, 1602588, 1100187, 1602594, 997224, 997230 |
| **Rivastigmine / Exelon** | 20 | 183379, 373797, 314215, 312836, 994808, 314214, 312835, 374628, 312834, 1805978, 725021, 725023, 1308569, 226667, 1308571, 226665, 226668, 226666, 751302, 725105 |
| **Galantamine / Razadyne** | 19 | 4637, 860693, 583097, 860695, 860707, 860715, 583132, 384642, 860901, 384641, 579148, 310436, 310437, 602734, 860697, 860709, 602737, 860717, 602736 |
| **Memantine / Namenda / Namzaric** | 34 | 6719, 996572, 754513, 996624, 996593, 996594, 996603, 996609, 996615, 577156, 996740, 372757, 996561, 250507, 996571, 403932, 1599802, 1599805, 1805420, 1599803, 1805425, 236685, 1858971, 1602588, 996633, 996634, 996597, 1602594, 996605, 996742, 996611, 996574, 996563, 996617 |

**Supplementary Table 2.** Raw and multiplicity-corrected P values for subgroup distribution comparisons between prescribed and nonprescribed patients.

| Dataset | Variable | P value, raw | P value, Bonferroni | P value, FDR |
| --- | --- | --- | --- | --- |
| OneFlorida+ | Sex | <0.001 | <0.001 | <0.001 |
| | Age | <0.001 | <0.001 | <0.001 |
| | Race | <0.001 | <0.001 | <0.001 |
| MGB | Sex | <0.001 | <0.001 | <0.001 |
| | Age | 0.598 | 1 | 0.829 |
| | Race | 0.829 | 1 | 0.829 |

**Supplementary Table 3.** Odds ratios and raw and multiplicity-corrected P values for subgroup comparisons relative to reference group.

| Dataset | Category | Reference category | OR | 95% CI | P value, raw | P value, Bonferroni | P value, FDR |
| --- | --- | --- | --- | --- | --- | --- | --- |
| OneFlorida+ | Male | Female | 1.12 | 1.10 to 1.15 | <0.001 | <0.001 | <0.001 |
| | 45–54 | 75–84 | 1.09 | 0.96 to 1.23 | 0.206 | 1 | 0.206 |

| | | | | | | | |
|---|---|---|---|---|---|---|---|
| | 55–64 | 75–84 | 1.15 | 1.10 to 1.21 | <0.001 | <0.001 | <0.001 |
| | 65–74 | 75–84 | 1.11 | 1.08 to 1.14 | <0.001 | <0.001 | <0.001 |
| | ≥85 | 75–84 | 0.6 | 0.59 to 0.62 | <0.001 | <0.001 | <0.001 |
| | Asian | White | 1.09 | 1.02 to 1.16 | 0.009 | 0.073 | 0.010 |
| | Black | White | 0.94 | 0.92 to 0.97 | <0.001 | <0.001 | <0.001 |
| | Others | White | 0.61 | 0.59 to 0.63 | <0.001 | <0.001 | <0.001 |
| MGB | Male | Female | 1.27 | 1.24 to 1.30 | <0.001 | <0.001 | <0.001 |
| | 45–54 | 75–84 | 0.86 | 0.77 to 0.96 | 0.009 | 0.072 | 0.012 |
| | 55–64 | 75–84 | 1.24 | 1.18 to 1.30 | <0.001 | <0.001 | <0.001 |
| | 65–74 | 75–84 | 1.18 | 1.14 to 1.21 | <0.001 | <0.001 | <0.001 |
| | ≥85 | 75–84 | 0.52 | 0.51 to 0.53 | <0.001 | <0.001 | <0.001 |
| | Asian | White | 1.03 | 0.86 to 1.23 | 0.766 | 1 | 0.766 |
| | Black | White | 0.94 | 0.81 to 1.08 | 0.358 | 1 | 0.409 |
| | Others | White | 0.74 | 0.67 to 0.81 | <0.001 | <0.001 | <0.001 |

**Supplementary Table 4.** Summary of monthly FDA-approved Alzheimer disease medication prescribing rates trend analyses using Joinpoint regression and interrupted time series analysis.

| | | Joinpoint regression | | | Interrupted time series analysis | | |
|---|---|---|---|---|---|---|---|
| Source | Segment | Period | MPC (95% CI) | P value | Period | Slope (95% CI) | P value |
| OneFlorida+ | 1 | 10-2015–07-2018 | 0.44 (0.33, 0.54) | **<0.001** | 10-2015–06-2018 | 0.26 (0.18, 0.34) | **<0.001** |
| | 2 | 07-2018–01-2022 | -0.08 (-0.15, -0.01) | **0.019** | 07-2018–02-2020 | -0.04 (-0.20, 0.13) | 0.666 |
| | 3 | 01-2022–09-2022 | 1.08 (0.13, 2.04) | **0.026** | 03-2020–06-2023 | 0.20 (0.14, 0.26) | **<0.001** |
| | 4 | 09-2022–06-2024 | 0.26 (0.13, 0.40) | **<0.001** | 07-2023–06-2024 | 0.10 (-0.24, 0.44) | 0.568 |
| MGB | 1 | 01-2017–12-2017 | 1.32 (0.06, 2.60) | **0.040** | 01-2017–06-2018 | 0.43 (0.19, 0.66) | **<0.001** |
| | 2 | 12-2017–09-2023 | -0.02 (-0.09, 0.05) | 0.593 | 07-2018–02-2020 | -0.02 (-0.22, 0.18) | 0.814 |
| | 3 | 09-2023–01-2025 | 1.42 (0.92, 1.92) | **<0.001** | 03-2020–06-2023 | 0.01 (-0.06, 0.09) | 0.713 |
| | 4 | 01-2025–12-2025 | 0.62 (0.04, 1.19) | **0.035** | 07-2023–12-2025 | 0.53 (0.42, 0.64) | **<0.001** |

**Supplementary Table 5.** Summary of monthly FDA-approved Alzheimer disease medication prescribing rates trend analyses based on subgroups using Joinpoint regression in OneFlorida+.

| Category | Source | Segment | Period | MPC (95% CI) | P value |
|---|---|---|---|---|---|
| Sex | Female | Segment 1 | 10-2015 to 07-2018 | 0.43 (0.32 to 0.54) | <0.001 |
| | Female | Segment 2 | 07-2018 to 01-2022 | -0.07 (-0.14 to -0.00) | 0.047 |
| | Female | Segment 3 | 01-2022 to 09-2022 | 0.91 (-0.08 to 1.90) | 0.07 |
| | Female | Segment 4 | 09-2022 to 06-2024 | 0.28 (0.14 to 0.41) | <0.001 |

| | | | | | |
|---|---|---|---|---|---|
| | Male | Segment 1 | 10-2015 to 09-2016 | 1.55 (0.62 to 2.49) | 0.001 |
| | Male | Segment 2 | 09-2016 to 10-2019 | 0.18 (0.06 to 0.31) | 0.005 |
| | Male | Segment 3 | 10-2019 to 01-2020 | -3.11 (-13.32 to 8.31) | 0.575 |
| | Male | Segment 4 | 01-2020 to 06-2024 | 0.39 (0.33 to 0.44) | <0.001 |
| Race | Non-White | Segment 1 | 10-2015 to 08-2016 | 0.78 (-0.22 to 1.80) | 0.127 |
| | Non-White | Segment 2 | 08-2016 to 05-2021 | 0.03 (-0.03 to 0.10) | 0.348 |
| | Non-White | Segment 3 | 05-2021 to 08-2021 | -1.09 (-10.86 to 9.75) | 0.835 |
| | Non-White | Segment 4 | 08-2021 to 06-2024 | 0.23 (0.12 to 0.33) | <0.001 |
| | White | Segment 1 | 10-2015 to 07-2018 | 0.49 (0.37 to 0.61) | <0.001 |
| | White | Segment 2 | 07-2018 to 01-2022 | -0.06 (-0.13 to 0.02) | 0.157 |
| | White | Segment 3 | 01-2022 to 04-2023 | 0.76 (0.44 to 1.09) | <0.001 |
| | White | Segment 4 | 04-2023 to 06-2024 | 0.04 (-0.22 to 0.30) | 0.743 |
| Age | 45–54 | Segment 1 | 10-2015 to 03-2016 | 9.44 (-6.78 to 28.48) | 0.267 |
| | 45–54 | Segment 2 | 03-2016 to 06-2023 | -0.15 (-0.28 to -0.01) | 0.033 |
| | 45–54 | Segment 3 | 06-2023 to 09-2023 | 7.83 (-22.69 to 50.41) | 0.654 |
| | 45–54 | Segment 4 | 09-2023 to 06-2024 | -3.89 (-6.93 to -0.75) | 0.016 |
| | 55–64 | Segment 1 | 10-2015 to 04-2020 | 0.14 (0.02 to 0.25) | 0.018 |
| | 55–64 | Segment 2 | 04-2020 to 07-2023 | -0.33 (-0.50 to -0.16) | <0.001 |
| | 55–64 | Segment 3 | 07-2023 to 10-2023 | 4.80 (-9.24 to 21.01) | 0.519 |
| | 55–64 | Segment 4 | 10-2023 to 06-2024 | -0.28 (-1.58 to 1.04) | 0.675 |
| | 65–74 | Segment 1 | 10-2015 to 06-2017 | 0.77 (0.42 to 1.12) | <0.001 |
| | 65–74 | Segment 2 | 06-2017 to 09-2017 | -1.57 (-12.36 to 10.54) | 0.787 |
| | 65–74 | Segment 3 | 09-2017 to 02-2022 | -0.03 (-0.10 to 0.05) | 0.467 |
| | 65–74 | Segment 4 | 02-2022 to 06-2024 | 0.35 (0.21 to 0.49) | <0.001 |
| | 75–84 | Segment 1 | 10-2015 to 08-2018 | 0.49 (0.36 to 0.62) | <0.001 |
| | 75–84 | Segment 2 | 08-2018 to 11-2020 | -0.24 (-0.42 to -0.06) | 0.009 |
| | 75–84 | Segment 3 | 11-2020 to 04-2024 | 0.29 (0.21 to 0.36) | <0.001 |
| | 75–84 | Segment 4 | 04-2024 to 06-2024 | -2.24 (-7.93 to 3.79) | 0.454 |
| | ≥85 | Segment 1 | 10-2015 to 07-2018 | 0.53 (0.35 to 0.71) | <0.001 |
| | ≥85 | Segment 2 | 07-2018 to 01-2022 | -0.09 (-0.21 to 0.03) | 0.159 |
| | ≥85 | Segment 3 | 01-2022 to 09-2022 | 1.91 (0.28 to 3.56) | 0.022 |
| | ≥85 | Segment 4 | 09-2022 to 06-2024 | 0.26 (0.03 to 0.49) | 0.026 |

**Supplementary Table 6.** Summary of monthly FDA-approved Alzheimer disease medication prescribing rates trend analyses based on subgroups using Joinpoint regression in MGB.

| Category | Source | Segment | Period | MPC (95% CI) | P value |
|---|---|---|---|---|---|
| Sex | Female | Segment 1 | 01-2017 to 03-2020 | 0.30 (0.12 to 0.47) | 0.001 |
| | Female | Segment 2 | 03-2020 to 06-2020 | -3.17 (-19.25 to 16.12) | 0.726 |

| | | | | | |
|---|---|---|---|---|---|
| | Female | Segment 3 | 06-2020 to 07-2023 | 0.20 (0.03 to 0.37) | 0.022 |
| | Female | Segment 4 | 07-2023 to 12-2025 | 1.13 (0.96 to 1.29) | <0.001 |
| | Male | Segment 1 | 01-2017 to 04-2017 | 16.65 (-0.20 to 36.34) | 0.053 |
| | Male | Segment 2 | 04-2017 to 09-2023 | -0.04 (-0.13 to 0.04) | 0.318 |
| | Male | Segment 3 | 09-2023 to 10-2025 | 0.87 (0.54 to 1.20) | <0.001 |
| | Male | Segment 4 | 10-2025 to 12-2025 | 3.99 (-7.13 to 16.44) | 0.494 |
| Race | Non-White | Segment 1 | 01-2017 to 03-2017 | 51.56 (-27.78 to 218.08) | 0.268 |
| | Non-White | Segment 2 | 03-2017 to 12-2024 | -0.05 (-0.19 to 0.10) | 0.516 |
| | Non-White | Segment 3 | 12-2024 to 03-2025 | 6.89 (-24.75 to 51.85) | 0.707 |
| | Non-White | Segment 4 | 03-2025 to 12-2025 | -1.72 (-4.64 to 1.29) | 0.256 |
| | White | Segment 1 | 01-2017 to 02-2018 | 0.53 (-0.49 to 1.56) | 0.303 |
| | White | Segment 2 | 02-2018 to 10-2023 | 0.01 (-0.07 to 0.08) | 0.832 |
| | White | Segment 3 | 10-2023 to 01-2025 | 1.57 (0.98 to 2.17) | <0.001 |
| | White | Segment 4 | 01-2025 to 12-2025 | 0.51 (-0.09 to 1.12) | 0.094 |
| Age | 45–54 | Segment 1 | 01-2017 to 03-2017 | 275.46 (-38.30 to 2184.88) | 0.149 |
| | 45–54 | Segment 2 | 03-2017 to 09-2022 | 0.53 (0.09 to 0.97) | 0.018 |
| | 45–54 | Segment 3 | 09-2022 to 12-2022 | -7.73 (-73.30 to 218.86) | 0.898 |
| | 45–54 | Segment 4 | 12-2022 to 12-2025 | 1.00 (0.17 to 1.85) | 0.019 |
| | 55–64 | Segment 1 | 01-2017 to 12-2017 | 7.88 (4.02 to 11.88) | <0.001 |
| | 55–64 | Segment 2 | 12-2017 to 06-2019 | -2.06 (-3.65 to -0.44) | 0.013 |
| | 55–64 | Segment 3 | 06-2019 to 03-2024 | 0.15 (-0.13 to 0.42) | 0.305 |
| | 55–64 | Segment 4 | 03-2024 to 12-2025 | 1.36 (0.71 to 2.02) | <0.001 |
| | 65–74 | Segment 1 | 01-2017 to 06-2017 | 10.22 (2.60 to 18.40) | 0.008 |
| | 65–74 | Segment 2 | 06-2017 to 09-2017 | -5.71 (-27.97 to 23.44) | 0.666 |
| | 65–74 | Segment 3 | 09-2017 to 05-2023 | -0.10 (-0.22 to 0.02) | 0.105 |
| | 65–74 | Segment 4 | 05-2023 to 12-2025 | 1.02 (0.78 to 1.26) | <0.001 |
| | 75–84 | Segment 1 | 01-2017 to 08-2021 | 0.09 (-0.04 to 0.22) | 0.183 |
| | 75–84 | Segment 2 | 08-2021 to 01-2024 | -0.14 (-0.44 to 0.16) | 0.355 |
| | 75–84 | Segment 3 | 01-2024 to 09-2024 | 1.56 (-0.52 to 3.69) | 0.141 |
| | 75–84 | Segment 4 | 09-2024 to 12-2025 | 0.69 (0.22 to 1.17) | 0.005 |
| | ≥85 | Segment 1 | 01-2017 to 03-2017 | -11.32 (-36.82 to 24.49) | 0.484 |
| | ≥85 | Segment 2 | 03-2017 to 02-2019 | 0.79 (0.13 to 1.45) | 0.019 |
| | ≥85 | Segment 3 | 02-2019 to 10-2022 | -0.20 (-0.41 to 0.01) | 0.068 |
| | ≥85 | Segment 4 | 10-2022 to 12-2025 | 0.86 (0.63 to 1.08) | <0.001 |

**Supplementary Table 7.** Summary of monthly FDA-approved Alzheimer disease medication prescribing rates trend analyses based on medication class using Joinpoint regression in OneFlorida+.

| Source | Segment | Period | MPC (95% CI) | P value |
|---|---|---|---|---|
| ChEI | Segment 1 | 10-2015 to 08-2016 | 1.08 (0.24 to 1.93) | 0.012 |
| | Segment 2 | 08-2016 to 10-2018 | 0.28 (0.10 to 0.45) | 0.002 |
| | Segment 3 | 10-2018 to 08-2021 | -0.17 (-0.28 to -0.06) | 0.003 |
| | Segment 4 | 08-2021 to 06-2024 | 0.23 (0.14 to 0.32) | <0.001 |
| DMT | Segment 1 | 07-2023 to 09-2023 | -21.50 (-70.98 to 112.34) | 0.536 |
| | Segment 2 | 09-2023 to 02-2024 | 17.25 (-12.29 to 56.74) | 0.203 |
| | Segment 3 | 02-2024 to 06-2024 | 35.84 (15.54 to 59.71) | 0.006 |
| Memantine | Segment 1 | 10-2015 to 10-2017 | 0.60 (0.36 to 0.85) | <0.001 |
| | Segment 2 | 10-2017 to 02-2019 | 1.13 (0.72 to 1.54) | <0.001 |
| | Segment 3 | 02-2019 to 10-2023 | 0.09 (0.04 to 0.13) | <0.001 |
| | Segment 4 | 10-2023 to 06-2024 | -0.57 (-1.30 to 0.17) | 0.129 |

**Supplementary Table 8.** Summary of monthly FDA-approved Alzheimer disease medication prescribing rates trend analyses based on medication class using Joinpoint regression in MGB.

| Source | Segment | Period | MPC (95% CI) | P value |
|---|---|---|---|---|
| ChEI | Segment 1 | 01-2017 to 01-2018 | 1.00 (-0.15 to 2.17) | 0.088 |
| | Segment 2 | 01-2018 to 06-2020 | -0.26 (-0.57 to 0.04) | 0.092 |
| | Segment 3 | 06-2020 to 01-2024 | 0.00 (-0.15 to 0.15) | 0.99 |
| | Segment 4 | 01-2024 to 12-2025 | -0.83 (-1.15 to -0.52) | <0.001 |
| DMT | Segment 1 | 11-2023 to 01-2024 | 99.23 (-5.84 to 321.57) | 0.069 |
| | Segment 2 | 01-2024 to 09-2024 | 20.89 (16.67 to 25.26) | <0.001 |
| | Segment 3 | 09-2024 to 12-2025 | 4.68 (4.17 to 5.19) | <0.001 |
| Memantine | Segment 1 | 01-2017 to 03-2020 | 0.65 (0.41 to 0.89) | <0.001 |
| | Segment 2 | 03-2020 to 06-2020 | -3.78 (-23.96 to 21.77) | 0.746 |
| | Segment 3 | 06-2020 to 12-2023 | 0.22 (0.04 to 0.39) | 0.017 |
| | Segment 4 | 12-2023 to 12-2025 | -1.11 (-1.44 to -0.77) | <0.001 |

**Supplementary Table 9.** Final-year prescribing rate ratios relative to reference subgroups and trend P values by medication class in OneFlorida+.

| Medication class | Source | Subgroup | Reference subgroup | Final-year RR (95% CI) | P for trend |
|---|---|---|---|---|---|
| ChEI | Age | 45-54 | 75-84 | 1.38 (1.12 to 1.69) | 0.884 |
| | Age | 55-64 | 75-84 | 1.05 (0.96 to 1.14) | 0.1 |
| | Age | 65-74 | 75-84 | 1.05 (1.00 to 1.11) | 0.354 |
| | Age | 85+ | 75-84 | 0.82 (0.78 to 0.86) | 0.002 |
| | Race | Non-White | White | 0.90 (0.86 to 0.95) | <0.001 |

| | | | | | |
|---|---|---|---|---|---|
| | Sex | Male | Female | 1.07 (1.03 to 1.12) | 0.211 |
| Memantine | Age | 45-54 | 75-84 | 1.04 (0.68 to 1.59) | 0.366 |
| | Age | 55-64 | 75-84 | 0.93 (0.79 to 1.09) | 0.003 |
| | Age | 65-74 | 75-84 | 0.99 (0.90 to 1.09) | 0.1 |
| | Age | 85+ | 75-84 | 0.85 (0.79 to 0.93) | 0.005 |
| | Race | Non-White | White | 0.83 (0.73 to 0.95) | 0.506 |
| | Sex | Male | Female | 1.06 (0.96 to 1.17) | 0.626 |
| DMT | Age | 45-54 | 75-84 | 0.96 (0.67 to 1.37) | <0.001 |
| | Age | 55-64 | 75-84 | 1.48 (1.33 to 1.65) | 0.568 |
| | Age | 65-74 | 75-84 | 1.52 (1.43 to 1.62) | <0.001 |
| | Age | 85+ | 75-84 | 0.01 (0.01 to 0.01) | <0.001 |
| | Race | Non-White | White | 0.01 (0.01 to 0.02) | <0.001 |
| | Sex | Male | Female | 0.75 (0.68 to 0.84) | <0.001 |

**Supplementary Table 10.** Final-year prescribing rate ratios relative to reference subgroups and trend P values by medication class in MGB.

| Medication class | Source | Subgroup | Reference subgroup | Final-year RR (95% CI) | P for trend |
|---|---|---|---|---|---|
| ChEI | Age | 45-54 | 75-84 | 0.89 (0.56 to 1.41) | 0.75 |
| | Age | 55-64 | 75-84 | 0.94 (0.80 to 1.10) | 0.228 |
| | Age | 65-74 | 75-84 | 0.99 (0.90 to 1.09) | 0.208 |
| | Age | 85+ | 75-84 | 0.81 (0.73 to 0.89) | 0.001 |
| | Race | Non-White | White | 1.13 (0.98 to 1.30) | 0.303 |
| | Sex | Male | Female | 1.04 (0.96 to 1.12) | 0.016 |
| Memantine | Age | 45-54 | 75-84 | 0.88 (0.48 to 1.62) | 0.492 |
| | Age | 55-64 | 75-84 | 0.73 (0.58 to 0.91) | 0.062 |
| | Age | 65-74 | 75-84 | 0.79 (0.69 to 0.91) | 0.037 |
| | Age | 85+ | 75-84 | 0.89 (0.78 to 1.00) | 0.004 |
| | Race | Non-White | White | 1.07 (0.81 to 1.41) | 0.795 |
| | Sex | Male | Female | 1.10 (0.96 to 1.26) | 0.476 |
| DMT | Age | 45-54 | 75-84 | 2.31 (0.32 to 16.79) | 0.955 |
| | Age | 55-64 | 75-84 | 2.12 (1.01 to 4.43) | 0.806 |
| | Age | 65-74 | 75-84 | 1.68 (0.98 to 2.87) | 0.768 |
| | Age | 85+ | 75-84 | 0.23 (0.07 to 0.75) | 0.802 |
| | Race | Non-White | White | 0.46 (0.04 to 5.63) | 0.99 |
| | Sex | Male | Female | 1.13 (0.51 to 2.50) | 0.727 |

### Supplementary Figures

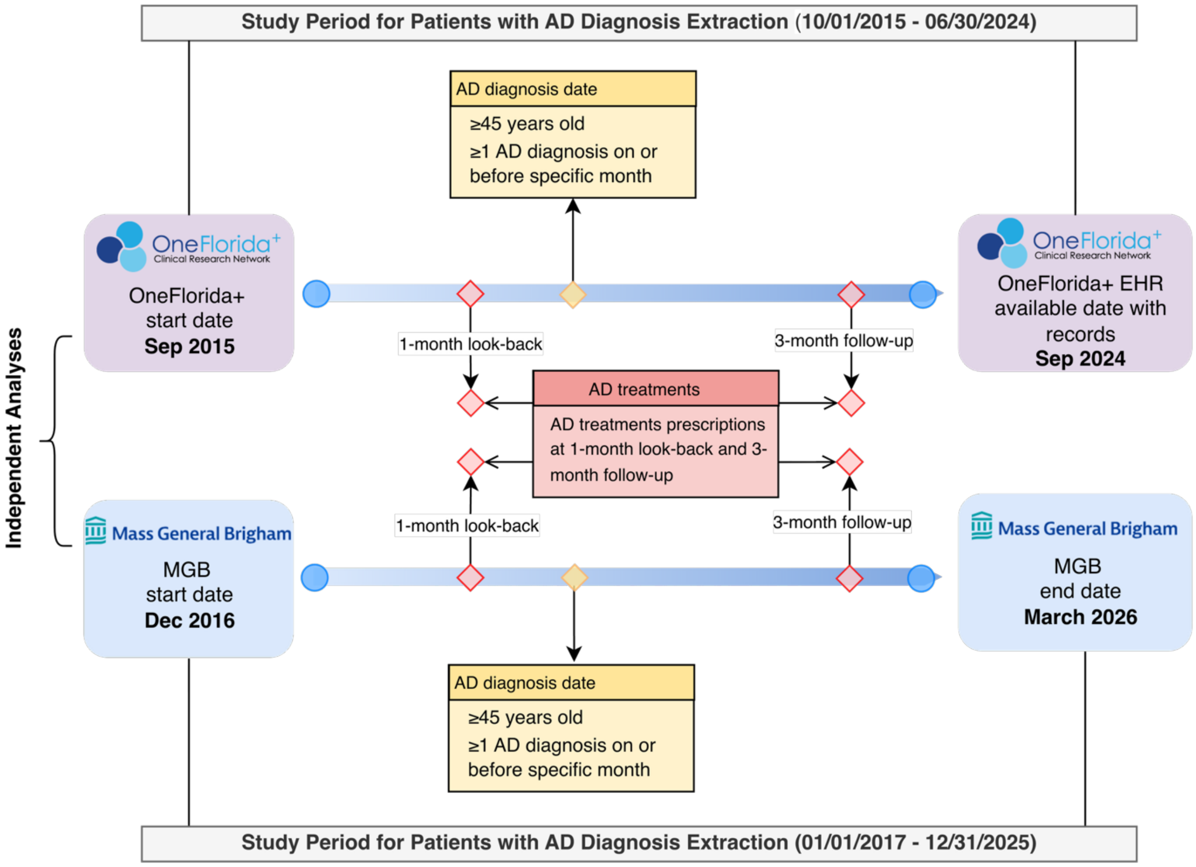


**Supplementary Figure 1.** Cohort development, study periods, and time windows for prescription extraction in OneFlorida+ and MGB. This figure illustrates cohort development and inclusion criteria for the 2 data sources, along with the source-independent study periods and the time windows used to define monthly FDA-approved AD medication prescribing rates, including a 1-month look-back period and a 3-month follow-up period. Analyses were conducted separately for OneFlorida+ and MGB.

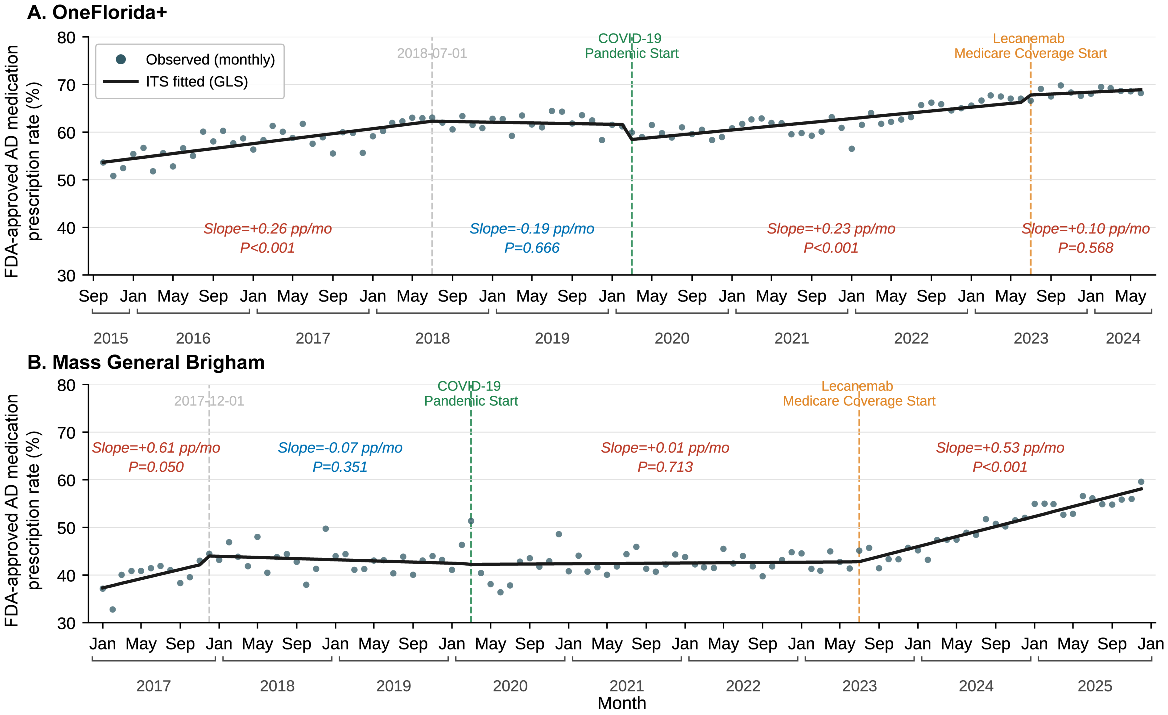


**Supplementary Figure 2.** Monthly trends in FDA-approved AD medication prescribing in OneFlorida+ and Mass General Brigham Cohorts Estimated by ITS. (A) OneFlorida+. (B) MGB. Slope indicates changes in percentage points per month, as identified by the ITS model. Dashed vertical lines indicate the first Joinpoint date from the Joinpoint model, the start of the COVID-19 pandemic, and the start of Medicare coverage for lecanemab.

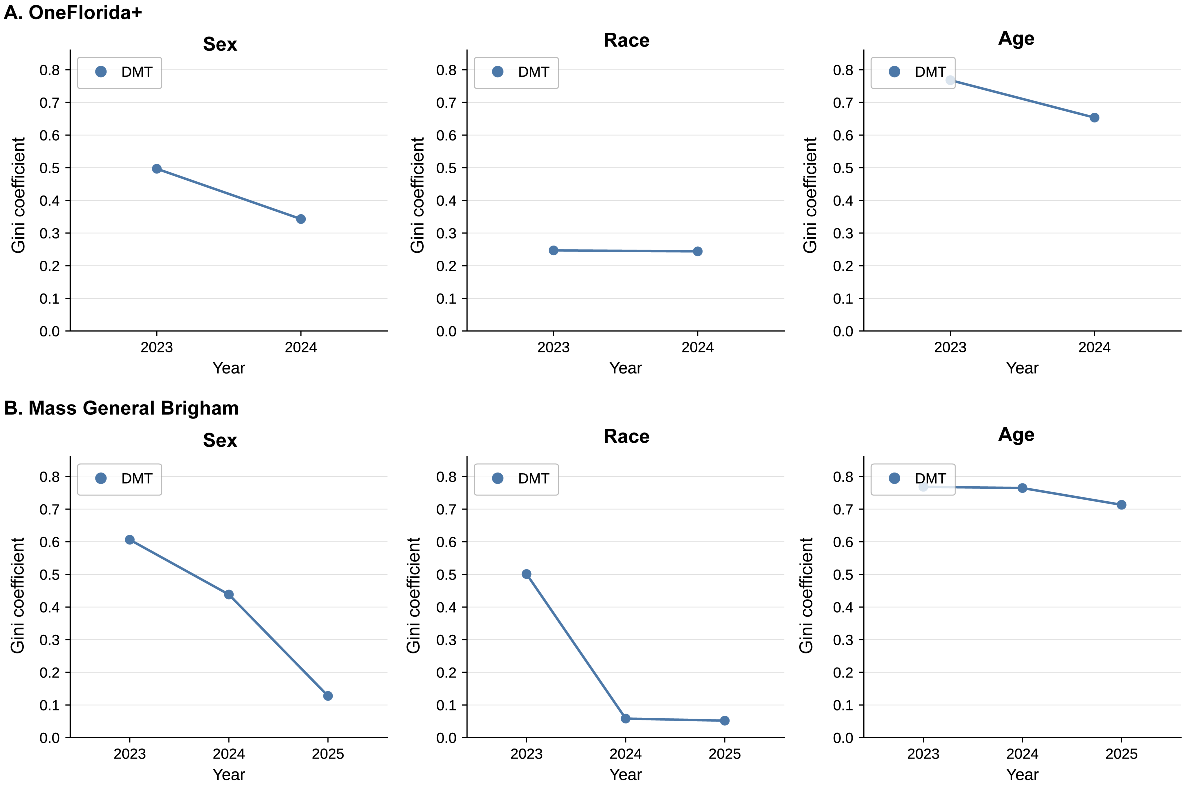


**Supplementary Figure 3.** Annual Gini coefficients for variations in DMT prescribing by medication class and subgroup. (A) OneFlorida+ grouped by sex, race, and age. (B) MGB grouped by sex, race and age.
